# The Diagnostic Accuracy of a Deep Learning Lung Auscultation Model for Tuberculosis Screening

**DOI:** 10.64898/2026.12.02.26369522

**Authors:** Victoria Dalay, Rutuja Nerurkar, Caitlin A. Moe, Kingsley Manoj Kumar, Sandra Mwebe, Daphne Naidoo, Nam Pham Thanh, Devasahayam J Christopher, Van Luong Dinh, Grant Theron, William Worodria, Alfred O. Andama, Charles Yu, Sonal Jain, Abel Villca, Vipin Agrawal, Hal Daseking, Utsav Agarwal, Dia Agrawal, Seda Yerlikaya, Claudia M. Denkinger, Adithya Cattamanchi, Devan Jaganath, Ha Phan, R2D2 TB Network

## Abstract

**Background:** Approximately 3 million tuberculosis (TB) cases go undetected annually. Chest X-ray, the main tool used to identify people who need confirmatory testing, requires imaging infrastructure that many peripheral health facilities in high-burden settings lack. Automated analysis of lung sounds from digital stethoscope recordings could offer a portable, low-cost TB screening option.

**Objective:** We sought to evaluate a deep learning lung sound model for TB screening in four high-burden countries.

**Methods:** Adults with presumptive TB were enrolled at outpatient clinics in the Philippines, Vietnam, Uganda, and South Africa as part of the R2D2 TB Network. Trained staff recorded lung sounds with a digital stethoscope at 20 anterior and posterior chest locations. TB status was determined using a microbiological reference standard combining Xpert MTB/RIF Ultra and liquid culture. The R2D2 study team randomly divided participants into training and test sets. Using the training data only, Audium Health developed a semi-supervised autoencoder (mel spectrogram reconstruction and contrastive learning fine-tuning) and two classification models, one based on the autoencoder and one based on Google HeAR embeddings. The R2D2 study team then determined the diagnostic accuracy of both models in the held-out test set and conducted subgroup analyses among people living with HIV (PLHIV) and diabetes.

**Results:** Of 323 participants assigned to the held-out test set, 158 had complete lung sound recordings, and 36 (23%) of these had microbiologically confirmed TB. The autoencoder achieved an area under the curve (AUC) of 0.76 (95% CI 0.67-0.86), with 75% sensitivity (95% CI 59-86%) and 77% specificity (95% CI 69-84%). The HeAR-based model had the same AUC, with 83% sensitivity (95% CI 68-92%) and 61% specificity (95% CI 53-70%). Although subgroups were small, among PLHIV and people with diabetes, the lung sound model achieved sensitivities of 50% (95% CI 9-90) and 100% (95% CI 43-100) and specificities of 68% (95% CI 46-84) and 82% (95% CI 52-94), respectively.

**Conclusions:** In a withheld internal test set, a deep learning lung sound model showed moderate discrimination, but below World Health Organization targets. Further optimization and external validation are needed to support use of lung sound models for TB screening.

## INTRODUCTION

An estimated 10.6 million people develop tuberculosis (TB) disease each year; however, approximately 3 million (28%) TB cases go undetected annually.^1^ A key contributor to this gap is the lack of reliable screening tools that can identify people who need confirmatory testing. Symptom screening is the most widely used approach, but it has limited accuracy and misses many people with TB, including those with subclinical disease.^2^ Chest X-ray (CXR) is more accurate, but it requires imaging equipment, reliable electricity, and trained personnel that are often unavailable at lower-level health facilities and in community settings.^3,4^ As a result, many people with TB are not referred for confirmatory testing, or are referred only after delays. To guide the development of new screening tools, the World Health Organization (WHO) has issued target product profiles (TPPs) for TB screening tests.^5^ The TPPs define three classes of screening tests, corresponding to different screening strategies: (1) a single-step screening test with at least 90% sensitivity and 60% specificity, (2) a high-sensitivity screening test with at least 90% sensitivity and 60% specificity, followed by a second screening test, or (3) a high-specificity screening test with at least 60% sensitivity and 98% specificity.^5^ Across all classes, the TPPs prioritize affordability and scalability, with the goals of expanding screening coverage, shortening the time to confirmatory testing and treatment, and lowering the cost of TB case finding in high-burden settings.^5,6^

Digital health instruments and artificial intelligence (AI) are expanding the options for TB screening. Computer-aided detection (CAD) software can automatically read CXRs and detect abnormalities associated with TB,^7^ but obtaining the image still requires equipment and trained personnel. Moreover, CXR-based screening faces challenges with wide variation in image quality, which can reduce screening performance, particularly where imaging infrastructure is limited.^8,9^

Auscultation is a central component of the physical examination for pulmonary disease, including TB, and lung sounds provide direct information about lung pathology. Digital stethoscopes are portable, have acceptable recording ranges and fidelity, and require no internet connection. Paired with a laptop or smartphone, they can be deployed in a wide range of settings for low-cost TB screening. AI-based lung auscultation has shown promise in the detection of abnormal lung sounds such as crackles, wheezes, and rhonchi to aid in the diagnosis of chronic obstructive pulmonary disease (COPD) and other lung diseases,^10–12^ and recent commercial AI digital stethoscope systems have demonstrated feasibility for respiratory disease detection in clinical settings.^13^ However, evidence on AI-based lung sound analysis for TB screening, particularly across multiple high-burden settings, remains limited. Our objective was to evaluate the TB screening performance of a novel deep learning lung sound model among adults with presumptive TB in four countries.

## METHODS

### Setting and Participants

Adults with presumptive TB were enrolled at outpatient clinics in four countries (Philippines, Vietnam, Uganda, and South Africa) between May 2021 and July 2022 as part of the Rapid Research in Diagnostics Development (R2D2) TB Network prospective diagnostic study.^14^ Briefly, adults (aged ≥ 18 years) presenting to study clinics for any reason were screened for a cough lasting two weeks or more. Individuals treated for active or latent TB in the last 12 months, had taken medications with antimycobacterial activity, or resided more than 20km from the study site were excluded.

### Study Procedures

Upon enrollment we collected detailed demographic information, TB symptoms, and medical history from each participant using a standardized case report form. We collected finger prick blood for human immunodeficiency virus (HIV) testing, venous blood was collected for diabetes screening and for CD4 testing on all HIV positive individuals, and up to three spot sputum samples for reference testing. Sputum was induced if participants were unable to expectorate spontaneously.

### Lung Sound Recording

Before collection of sputum samples, we recorded lung sounds from each participant using the Stethee Pro (M3DICINE; Brisbane, Australia) digital stethoscope. The Stethee Pro operates with a frequency range of 20-2000 Hz and sample rate of 16 kHz, providing suitable acoustic capture for detailed lung sound analysis.^15^ Twenty-second normal breathing auscultation recordings were obtained from twenty locations total: ten on each hemithorax (three anterior, three lateral, three posterior, and one apical). Audio recordings were stored in .wav format and uploaded to a secure server.

### Reference Standard

Microbiological reference standard testing was based on sputum culture results and sputum Xpert MTB/RIF Ultra (Xpert Ultra; Cepheid, Sunnyvale, CA, USA). Our reference standard defined TB-positive by any positive sputum Xpert Ultra result at ‘very low’ grade or higher, any positive culture result in liquid (MGIT; Becton Dickinson, Franklin Lakes, NJ, USA) media, or two ‘trace’ Xpert Ultra results. Single trace-positive Xpert Ultra results were confirmed by repeat testing or culture. TB-negative was defined as no positive result on sputum Xpert or culture, together with at least one negative culture. TB-indeterminate was defined as no positive result on Xpert or culture, fewer than two trace Xpert ultra results, and fewer than two negative cultures due to contamination, and were excluded from analysis.

### Data Splits

Before model development, the R2D2 study team randomly assigned participants to a training set (75%) and held-out test set (25%). A table of characteristics of each allocation is shown in **Table S1**. The R2D2 study team shared the training data of de-identified recordings and reference standard results with Audium Health (Palo Alto, California, USA). Audium Health further split the training set into training (67%), fine-tuning (20%) and calibration (13%) sets. The R2D2 study team did not share the held-out test set with Audium Health.

### Quality Filtering

For all sounds, quality filtering criteria were applied using automated metrics, including signal-to-noise ratio thresholds, and manual review. Participants with missing or unretrievable audio files, a recording count other than 20, or poor audio quality or excessive background noise were excluded. Participants with TB-indeterminate results were also excluded. The number of participants excluded at each step is reported in the Results (**Figure 1**).

**Figure 1.**
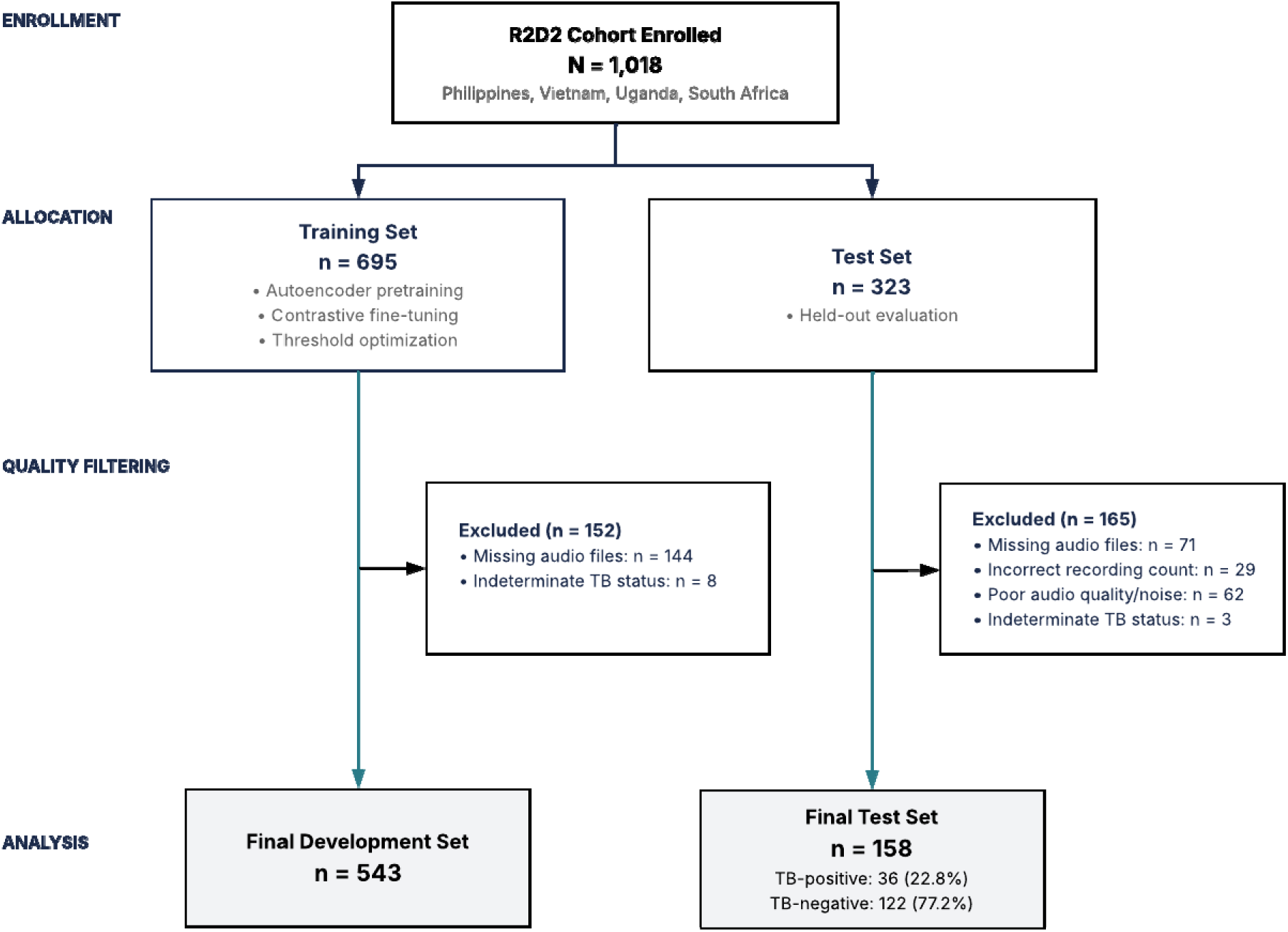
CONSORT Participant inclusion and allocation

### Model Development

Audium Health developed a semi-supervised autoencoder model for TB classification from lung sound recordings using a two-stage training approach: (1) unsupervised autoencoder pretraining for mel spectrogram reconstruction, and (2) semi-supervised contrastive learning using TB labels to fine-tune embeddings for improved discrimination between TB-positive and TB-negative acoustic patterns. Unsupervised pretraining learns general lung sound representations without relying on labels, which is useful when data are limited. Label-guided contrastive learning then adds discrimination between TB-positive and TB-negative recordings. As a comparator to the autoencoder-based approach, Audium Health also developed a TB classification model using embeddings from Health Acoustic Representations (HeAR), a self-supervised foundation model for health acoustics developed by Google Research (Alphabet, Inc., Mountain View, USA).^16,17^ For details on the Audium Health audio processing and model development, see Supplemental Methods.

### Model evaluation

Once the Audium Health models were developed, they were shared with the R2D2 study team with pre-processing and quality filtering code. R2D2 then independently applied the pre-processing, quality filtering, and model to the held-out test set without access to Audium Health.

### Statistical Analysis

The autoencoder-based model (primary) and HeAR-based model (comparator) were assessed on the held-out test set by the R2D2 study team after quality filtering (N=158). We estimated the area under the receiver operating characteristic curve (AUC) with 95% confidence intervals (CIs). Because the autoencoder confidence score is a bounded transform of the reconstruction error (0 at or below the lower boundary, 1 at or above the upper boundary, and linear between), most patients receive a score at one of the two extremes. The empirical ROC is therefore defined by only a small number of interior thresholds and appears as a few discrete operating points joined by linear interpolation rather than a smooth curve. We also estimated sensitivity and specificity with Wilson 95% CIs, which provides accurate coverage for binomial proportions even with moderate sample sizes. For each model, the cutpoint was selected as the optimal Youden’s index in the test set (0.45 for the primary model; 0.23 for the comparator).

We determined if the accuracy estimates achieved the WHO Target Product Profile criteria for a high sensitivity (≥90% sensitivity with ≥60% specificity) TB screening test.^5^ We compared sensitivity and specificity between models using McNemar’s test for paired proportions with Exact 95% CIs. Subgroup analyses were planned *a priori* to assess performance across clinically relevant patient populations including HIV status, diabetes mellitus status, and prior TB history.

Analyses were performed in Python version 3.11.0 and Stata version 18 (StataCorp, College Station, USA).

### Blinding and Bias Mitigation

Several design features were designed to reduce bias across the multi-country study. Participants were enrolled prospectively before their TB status was known. Lung sounds were recorded before sputum collection to avoid any influence of irritation associated with sputum collection on recording quality or technique. The microbiological reference standard (MRS) was performed independently without knowledge of audio analysis results.

### Ethics Statement

This study was registered on ClinicalTrials.gov (NCT04923958). Written informed consent was obtained from all participants. Ethical approval for the study was obtained from research ethics committees at the University of California San Francisco (USA), the University of Heidelberg (Germany), De La Salle Health Sciences Institute (Philippines), Stellenbosch University (South Africa), Uganda National Council for Science and Technology (Uganda), and Hanoi Lung Hospital (Vietnam). This study conforms to the Standards for Reporting of Diagnostic Accuracy Studies in Artificial Intelligence (STARD-AI) reporting guidelines.^18^

## RESULTS

### Cohort Flow

Across the four countries, 1,018 participants were enrolled in the R2D2 study with lung sound recordings for this evaluation, and 695 were allocated to model development with 323 allocated to a held-out test set. In the development set, 152 participants were excluded for missing audio (n=144) or indeterminate reference standard (n=8), leaving 543 participants for model development. In the test set, 165 participants were excluded (71 missing audio files, 29 for incorrect recording counts, 62 for poor audio quality, and 3 for indeterminate TB classification), leaving 158 participants in the final analysis (**Figure 1**).

### Patient Characteristics

The overall TB prevalence in the final test set data was 22.8%, and other characteristics are presented in **Table 1** by country. Of the 158 patients in the final test set, 65 (41%) were female, and median age was 44 (interquartile range [IQR] 33-55). People living with HIV (n= 21, 13%) were enrolled from South Africa and Uganda. Diabetes prevalence was 8.9% overall (n=14) and highest in Vietnam (n=9, 18%). Nearly a quarter (36; 23%) of the participants reported prior TB, the majority from South Africa (n=19, 53%). Overall, 36 (23%) were TB-positive by MRS, with highest prevalences in Uganda (34%) and Vietnam (41%). Characteristics of the training set were similar to the test set (Table S2): median age was 42 years (IQR 29-56), 257 (47%) were female, 90 (17%) were living with HIV, 122 (22%) reported prior TB, and 129 (24%) were TB-positive by MRS.

**Table 1.** Test set participant characteristics, N=158.

|  | **Overall** | **Philippines (N=42)** | **South Africa (N=35)** | **Uganda (N=32)** | **Vietnam (N=49)** |
|  | n (%) |  |  |  |  |
|---|---|---|---|---|---|
| Age, median (IQR) | 44 (33-55) | 37 (24-54) | 44 (35-51) | 36 (30-46) | 54 (47-64) |
| *Age group* |  |  |  |  |  |
| 18-49 | 99 (62.7%) | 30 (71.4%) | 25 (71.4%) | 26 (81.2%) | 18 (36.7%) |
| 50+ | 59 (37.3%) | 12 (28.6%) | 10 (28.6%) | 6 (18.8%) | 31 (63.3%) |
| *Sex* |  |  |  |  |  |
| Male | 93 (58.9%) | 23 (54.8%) | 20 (57.1%) | 19 (59.4%) | 31 (63.3%) |
| Female | 65 (41.1%) | 19 (45.2%) | 15 (42.9%) | 13 (40.6%) | 18 (36.7%) |
| *HIV Status\** |  |  |  |  |  |
| Negative | 136 (86.6%) | 42 (100.0%) | 21 (60.0%) | 25 (78.1%) | 48 (100.0%) |
| Positive | 21 (13.4%) | 0 (0.0%) | 14 (40.0%) | 7 (21.9%) | 0 (0.0%) |
| *Diabetes status* |  |  |  |  |  |
| Negative | 144 (91.1%) | 39 (92.9%) | 34 (97.1%) | 31 (96.9%) | 40 (81.6%) |
| Positive | 14 (8.9%) | 3 (7.1%) | 1 (2.9%) | 1 (3.1%) | 9 (18.4%) |
| *BMI* |  |  |  |  |  |
| <18.5 | 35 (22.2%) | 5 (11.9%) | 10 (28.6%) | 6 (18.8%) | 14 (28.6%) |
| ≥18.5 | 123 (77.8%) | 37 (88.1%) | 25 (71.4%) | 26 (81.2%) | 35 (71.4%) |
| *Prior TB* |  |  |  |  |  |
| Yes | 36 (22.8%) | 5 (11.9%) | 19 (54.3%) | 4 (12.5%) | 8 (16.3%) |
| No | 122 (77.2%) | 37 (88.1%) | 16 (45.7%) | 28 (87.5%) | 41 (83.7%) |
| *Sputum Xpert Ultra* |  |  |  |  |  |
| Negative | 124 (78.5%) | 41 (97.6%) | 31 (88.6%) | 21 (65.6%) | 31 (63.3%) |
| Positive | 32 (20.3%) | 1 (2.4%) | 3 (8.6%) | 10 (31.2%) | 18 (36.7%) |
| Indeterminate | 2 (1.3%) | 0 (0.0%) | 1 (2.9%) | 1 (3.1%) | 0 (0.0%) |
| *TB status (MRS)* |  |  |  |  |  |
| Negative | 122 (77.2%) | 40 (95.2%) | 32 (91.4%) | 21 (65.6%) | 29 (59.2%) |
| Positive | 36 (22.8%) | 2 (4.8%) | 3 (8.6%) | 11 (34.4%) | 20 (40.8%) |

\*missing for n=1.
Abbreviations: IQR, interquartile range; MRS, microbiological reference standard.

### Primary Model Performance

The primary model achieved an AUC of 0.76 (95% CI 0.67-0.86) (**Figure 2**). At the cutpoint of 0.45, the autoencoder model correctly identified 27 of 36 TB-positive patients (75% sensitivity, 95% CI: 59-86%) and 94 of 122 TB-negative patients (77% specificity, 95% CI: 69-84%) (**Table 2**). As a sensitivity analysis, we also assessed the autoencoder model’s performance with a cutpoint of 0.5. Using this cutpoint, the specificity was the same (77%, 95% CI 69-84), and the sensitivity decreased slightly to 72% (95% CI 56-84) reflecting a single missed case of TB-positive (26 vs. 27 with the optimal cutpoint).

**Figure 2.**
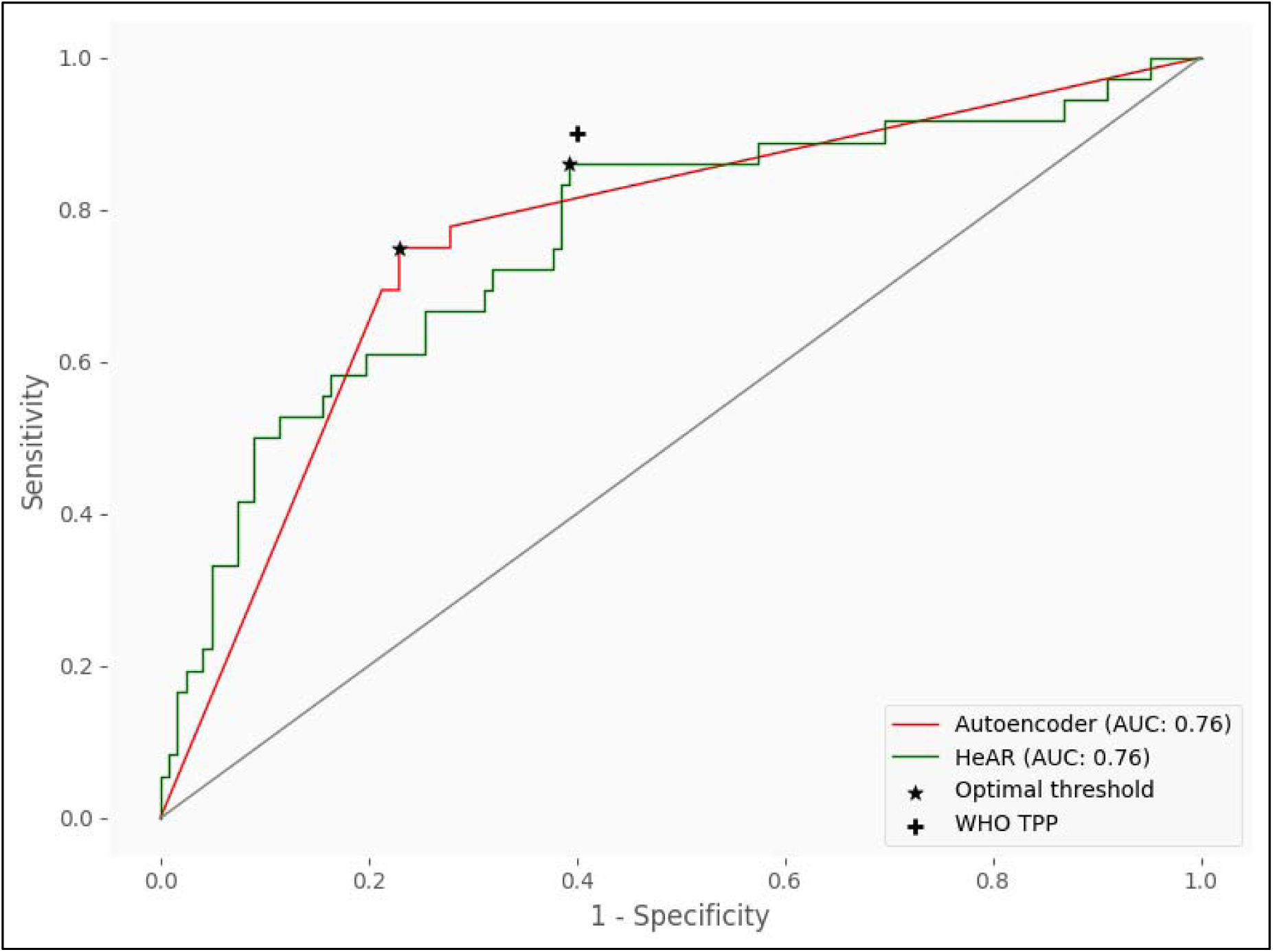
Receiver operating characteristic curves for Autoencoder and HeAR models

**Table 2.** Primary results for TB classification by lung auscultation model.

|  | **Autoencoder model** | **HeAR model** | **Difference** |  |
|  |  |  | **% (95% CI)** | **P-value** |
|---|---|---|---|---|
| AUC (95% CI) | 0.76 (0.67 - 0.86) | 0.76 (0.67 - 0.86) |  |  |
| Optimal cut-point | 0.4527 | 0.2289 |  |  |
| Overall sensitivity, % (95% CI) [n/N] | 0.75 (0.59 – 0.86) [27/36] | 0.83 (0.68 – 0.92) [30/36] | -8.3 (-23.0, 6.3) | 0.38 |
| Overall specificity, % (95% CI) [n/N] | 0.77 (0.69 – 0.84) [94/122] | 0.61 (0.53 – 0.70) [75/122] | 15.6 (6.6, 24.6) | 0.001 |

### Comparator Model Performance

The comparator model also achieved an AUC of 0.76 (95% CI 0.67-0.86) (**Figure 2**). At the cutpoint of 0.23, it correctly identified 30 of 36 individuals with TB (sensitivity 83% [95% CI 68-92%]) and 75 of 122 individuals without TB (specificity 61% [95% CI 53-70%]). Compared with the HeAR model, autoencoder primary model had 8.3 percentage points lower sensitivity (95% CI −23 to 6; p=0.38), and 15.6 percentage points higher specificity (95% CI 7 to 25; p=0.001) (**Table 2**). Neither model met the WHO TPP minimum sensitivity of 90% for a high-sensitivity screening test.

### Subgroup Analysis

**Table 3** presents primary model performance by subgroup. Subgroups were small, and confidence intervals were wide. Among PLHIV (n=21), sensitivity was 50% ([1/2]; 95% CI 9-90), with a specificity of 68% ([13/19]; 95% CI 46-84). Among people with diabetes (n=14), sensitivity was 100% ([3/3]; 95% CI 43-100), and specificity was 82% ([9/11]; 95% CI 52-94). Point estimates of sensitivity were higher among men, adults aged ≥50 years, and participants with prior history of TB.

**Table 3.** Subgroup analysis of sensitivity and specificity for each model, N=158.

|  | **Autoencoder model**<br>Cutpoint: 0.4527 |  |
|  | Sens (95% CI) [n/N] | Spec (95% CI) [n/N] |
|---|---|---|
| *Sex* |  |  |
| Male (N=93) | 0.85 (0.66 – 0.93) [22/26] | 0.73 (0.61 – 0.82) [49/67] |
| Female (N=65) | 0.50 (0.23 – 0.76) [5/10] | 0.81 (0.69 – 0.89) [45/55] |
| *Age group* |  |  |
| 18-49 (N=99) | 0.65 (0.46 – 0.80) [17/26] | 0.76 (0.65 – 0.84) [56/73] |
| 50+ (N=59) | 1.00 (0.72 – 1.00) [10/10] | 0.78 (0.65 – 0.88) [38/49] |
| *HIV Status\** |  |  |
| Negative (N=136) | 0.76 (0.60 – 0.87) [26/34] | 0.78 (0.69 – 0.85) [80/102] |
| Positive (N=21) | 0.50 (0.09 – 0.90) [1/2] | 0.68 (0.46 – 0.84) [13/19] |
| *Diabetes status* |  |  |
| Negative (N=144) | 0.73 (0.55 – 0.84) [24/33] | 0.77 (0.67 – 0.83) [85/111] |
| Positive (N=14) | 1.00 (0.43 – 1.00) [3/3] | 0.82 (0.52 – 0.94) [9/11] |
| *BMI* |  |  |
| <18.5 (N=35) | 0.82 (0.58 – 0.93) [14/17] | 0.78 (0.54 – 0.90) [14/18] |
| ≥18.5 (N=123) | 0.68 (0.46 – 0.84) [13/19] | 0.77 (0.67 – 0.83) [80/104] |
| *Prior TB* |  |  |
| Yes (N=36) | 1.00 (0.34 – 1.00) [2/2] | 0.76 (0.60 – 0.87) [26/34] |
| No (N=122) | 0.73 (0.56 – 0.85) [25/34] | 0.77 (0.67 – 0.84) [68/88] |

\*missing for n=1

## DISCUSSION

In this multi-country study, the Audium Health lung sound model achieved moderate discrimination for TB (AUC 0.76) among adults with presumptive TB. At the optimized cutpoint, the primary model had 75% sensitivity and 77% specificity. Although the autoencoder model exceeded the WHO TPP specificity target, neither model met the WHO TPP minimum sensitivity for a high-sensitivity screening test.^5^ These findings overall suggest that lung sounds may discriminate pulmonary TB disease, but further optimization, training in data from screening populations, and external validation are needed before use as a TB screening tool.

Our findings are consistent with another evaluation of AI-based lung sound analysis for TB detection.^13^ A case-control study in primary care clinics in South Africa, using a different digital stethoscope and a transformer-based model, reported a similar AUC of 0.79 in a held-out test set, with 89.9% sensitivity and 50.4% specificity.^19^ Compared to our study, the 1:1 case-control evaluation included a higher proportion of TB-positive cases, which may have led to the higher sensitivity reported as the authors acknowledged.^19^ Lung sound models have shown higher accuracy for conditions like pneumonia,^20,21^ COVID-19,^22^ and asthma.^23,24^ TB may be harder to detect acoustically because the extent and presentation of pulmonary disease vary widely, and comorbid conditions such as HIV can alter disease presentation.^25^ Possible avenues to further optimize performance for TB screening include expanding training data, ensemble methods, and combining lung sounds with clinical variables or other non-sputum tests.

Subgroup estimates were too imprecise to assess whether performance differed across populations. Only two PLHIV and three people with diabetes had TB. For automated CXR interpretation, performance varies with population characteristics, and positivity thresholds may need adjustment by population.^26^ Whether the same applies to lung sound models will require datasets with enough TB cases in key subgroups to estimate performance and assess population-specific thresholds.

The two models we assessed had identical AUCs. The difference in sensitivity and specificity between them therefore largely reflects where each optimal cutpoint fell on similar ROC curves, not a difference in discriminatory ability. The HeAR-based model used a frozen general-purpose acoustic encoder and required training only on a downstream classifier, yet performed as well as the purpose-built autoencoder. In this dataset, lung sound-specific pretraining did not improve discrimination. HeAR was pretrained on a large corpus of health-related audio, so its performance suggests that TB-relevant acoustic signal can be recovered even from a general-purpose representation.

The models also differ in ways relevant to deployment. The HeAR approach may be simpler to adapt to new settings or devices, because only the downstream classifier needed training. The autoencoder’s bounded confidence score placed most participants at 0 or 1. This limited the number of available operating points and estimation of specificity at exactly 90% sensitivity. A score with finer resolution would allow cutpoints to be chosen for specific screening strategies. Whether either encoder method generalizes better across sites and devices remains to be tested.

Strengths of this study include a prospectively enrolled cohort from four countries with different TB epidemiology and patient populations. The comprehensive MRS combining Xpert Ultra and liquid culture minimized misclassification bias. Audio recordings were obtained before sputum collection, and microbiological testing was performed without knowledge of audio results. The model developer and evaluators had separate, independent roles; the developer did not have access to the held-out test set, and did not conduct or interpret the accuracy findings.

There were several limitations. First, cutpoints were selected in the test set, so sensitivity and specificity at those operating points may be overestimated and external validation is needed. Because the autoencoder’s bounded confidence score produced too few operating points to estimate specificity at 90% sensitivity, we selected cutpoints using Youden’s index rather than anchoring them to the WHO TPP sensitivity target. Second, the final test set of 158 patients included only 36 TB-positive participants. Estimates are therefore imprecise, particularly for subgroup analyses which rest on very few TB cases. Third, audio quality was a significant operational challenge: 51% of initially available test set recordings were excluded due to quality and file issues, including missing files, incorrect recording counts, and excessive background noise. In operational deployment, real-time quality feedback could allow technicians to re-record before a patient leaves the clinic, reducing exclusions; the feasibility and workflow impact of such quality checks should be evaluated prospectively. Fourth, the test set was drawn from the same cohort, sites, and stethoscope as the development data, so this is an internal validation. Generalization to other digital stethoscope devices, healthcare settings, and patient populations has not been established. External validation is needed before the model can be applied to other devices, settings, or populations, and recalibration of the MSE boundaries and cutpoints may be needed in populations with different TB prevalence or disease spectrum. Finally, participants were adults with presumptive TB who had a cough lasting two weeks or more. The WHO TPPs are intended for systematic screening of people at risk regardless of symptoms, so performance may differ in screening populations, which have lower TB prevalence and a different disease spectrum. Models may need ot be trained on data from those populations.

## CONCLUSIONS

In a prospectively enrolled multi-country cohort, the Audium Health deep learning lung sound model showed moderate discrimination for TB, but did not reach WHO TPP targets for high-sensitivity screening. Digital stethoscopes are portable and require little infrastructure, which could extend TB screening to settings without imaging. However, before lung sound analysis can contribute to TB case finding, it will need improved sensitivity, reliable recording quality, and external validation.

## Data Availability

All test set data produced in the present study are available upon reasonable request to the authors

## Funding

R2D2 TB Network: NIH/NIAID FEND for TB Program U01AI152087 / R01AI190419, NIH/NHLBI R01HL169449, and NHLBI T32HL166114 (CM).

## Acknowledgments

We thank the participants, study site and laboratory staff.

## Conflicts of Interest

AV, VA, HD, UA, and DA are employed at Audium Health

## Trial registration

clinicaltrials.gov NCT04923958

## Notes

### Clinical Trial

NCT04923958

### Author Declarations

Ethics committee of University of California San Francisco gave ethical approval for this work. Ethics committee of the University of Heidelberg gave ethical approval for this work. Ethics committee of the De La Salle Health Sciences Institute (Philippines) gave ethical approval for this work. Ethics committee of Stellenbosch University (South Africa) gave ethical approval for this work. Ethics committee of Uganda National Council for Science and Technology (Uganda) gave ethical approval for this work. Ethics committee of Hanoi Lung Hospital (Vietnam) gave ethical approval for this work.

