## Supplement for "The Diagnostic Accuracy of a Deep Learning Lung Auscultation Model for Tuberculosis Screening"

**SUPPLEMENTARY MATERIAL**

| **Supplementary Methods.** Audio preprocessing, Architecture, Training, Contrastive fine-tuning, Classification, and Comparator Model…………………………………………………………………………...... | **1-3** |
| --- | --- |
| **Figure S1.** Audio Processing Pipeline. From raw audio recordings to TB classification via preprocessing, feature extraction, and anomaly detection……………………………………………………………………….... | **4** |
| **Figure S2.** Deep Learning Autoencoder Architecture……………………………………………………………. | **5** |
| **Figure S3.** Two-stage Training Workflow. Unsupervised pretraining followed by contrastive learning fine-tuning with TB labels…………………………………………………………………………………………………. | **6** |
| **Table S1.** Participant characteristics of training and test set allocations (N=1018)…………………………… | **7** |
| **Table S2.** Participant characteristics of training set (N=695)……………………………………………………. | **7** |
| **Table S3.** R2D2 TB Network Authorship Group…………………………………………………………………... | **8-10** |

**Supplementary Methods**

*Audio Preprocessing*

Raw audio files were processed through a standardized preprocessing pipeline incorporating advanced DSP noise detection functions and filtering algorithms (**Figure S1**). Recordings were first resampled to 16 kHz mono format to ensure consistent sampling across all audio files. Voice Activity Detection (VAD) using the Silero VAD model identified and retained breathing segments, filtering out speech, while removing silence periods that do not contribute to diagnostic information. Click and artifact detection algorithms filtered non-physiological sounds including stethoscope friction, ambient noise, and speech interference through spectral analysis and temporal pattern recognition. The cleaned audio was then segmented into 4-second windows with a 0.5-second minimum step size, creating overlapping segments for temporal continuity and ensuring comprehensive acoustic coverage. Finally, each segment was transformed into a 128-band mel spectrogram representation using a Hann window with 25ms frame length and 10ms hop, yielding 72 time frames × 128 mel bands per segment optimized for respiratory sound analysis.

*Architecture*

The autoencoder employed a Masked AutoEncoder with modified WaveNet architecture incorporating dilated convolutions for multi-scale temporal feature extraction. The core autoencoder consisted of an input mel spectrogram (72 × 128 dimensions), a modified WaveNet encoder-decoder with dilated convolutions for multi-scale temporal pattern extraction, and output as the reconstructed mel spectrogram (**Figure S2**). The architecture incorporates a time-aware embedding mechanism that preserves temporal structure throughout the encoding process.

*Training*

For model training, Audium Health employed log-cosh loss, defined as log(cosh(predicted - target)), which approximates mean squared error for small reconstruction errors but transitions to linear behavior for large errors (**Figure S3**). This property makes the loss function less sensitive to outliers than standard MSE—an advantage for lung sound analysis where occasional artifacts or noisy recordings may produce extreme reconstruction errors that should not dominate the training objective. Optimization used the Adam optimizer with default learning rate (0.001), running for up to 1000 epochs with early stopping triggered after 50 epochs without improvement to prevent overfitting.

The trained model enables deployment on edge devices (including smartphones) without requiring GPU acceleration or internet connectivity after initial setup, making it suitable for point-of-care use in resource-limited settings and enabling the target 3-5 minute screening capability by clinical aides.

*Contrastive Fine-Tuning*

Audium Health fine-tuned the embeddings using contrastive learning with TB labels from the fine-tuning set. Contrastive learning optimizes an embedding space by drawing together samples that share a label and separating samples that do not.^15,16^ A modified contrastive loss function was used with labels supplied for each sample rather than through explicit pairs. To address class imbalance, TB-positive samples were upweighted relative to TB-negative samples.

*Classification*

Classification was based on reconstruction error (MSE) between the original and reconstructed mel spectrogram. For each patient, MSE values were computed for all 4-second windows across all recordings (up to 20 auscultation locations × multiple windows per recording), yielding approximately 200 segments per patient. Patient-level MSE was calculated as the mean MSE across all windows.

Audium Health set upper and lower MSE boundary thresholds in the calibration set by optimizing Youden's Index (sensitivity + specificity - 1). Each participant’s MSE was then converted to a confidence score from 0 to 1 by linear interpolation between the boundaries. MSE at or below the lower boundary scored 0, and MSE at or above the upper boundary scored 1. Participants with a confidence score at or above the cutpoint (see Statistical Analysis) were classified as TB-positive.

**Comparator Model: HeAR-based classifier**

HeAR was pretrained on approximately 313 million two-second audio clips.^17^ Lung sound recordings were resampled to 16 kHz mono and segmented into 2-second windows with 10% overlap (1.8-second hop), matching the fixed 2-second, 16 kHz input required by the HeAR encoder. Each segment was passed through the pre-trained HeAR encoder to generate a fixed-length embedding, without fine-tuning the underlying HeAR model weights. A classifier was trained on these embeddings using the same training set used for autoencoder pretraining, with TB status as the outcome. Patient-level classification was derived by averaging segment-level predicted probabilities across all windows and auscultation locations for each patient, consistent with the patient-level MSE aggregation used for the autoencoder model.

**Figure S1.** Audio Processing Pipeline. From raw audio recordings to TB classification via preprocessing, feature extraction, and anomaly detection.

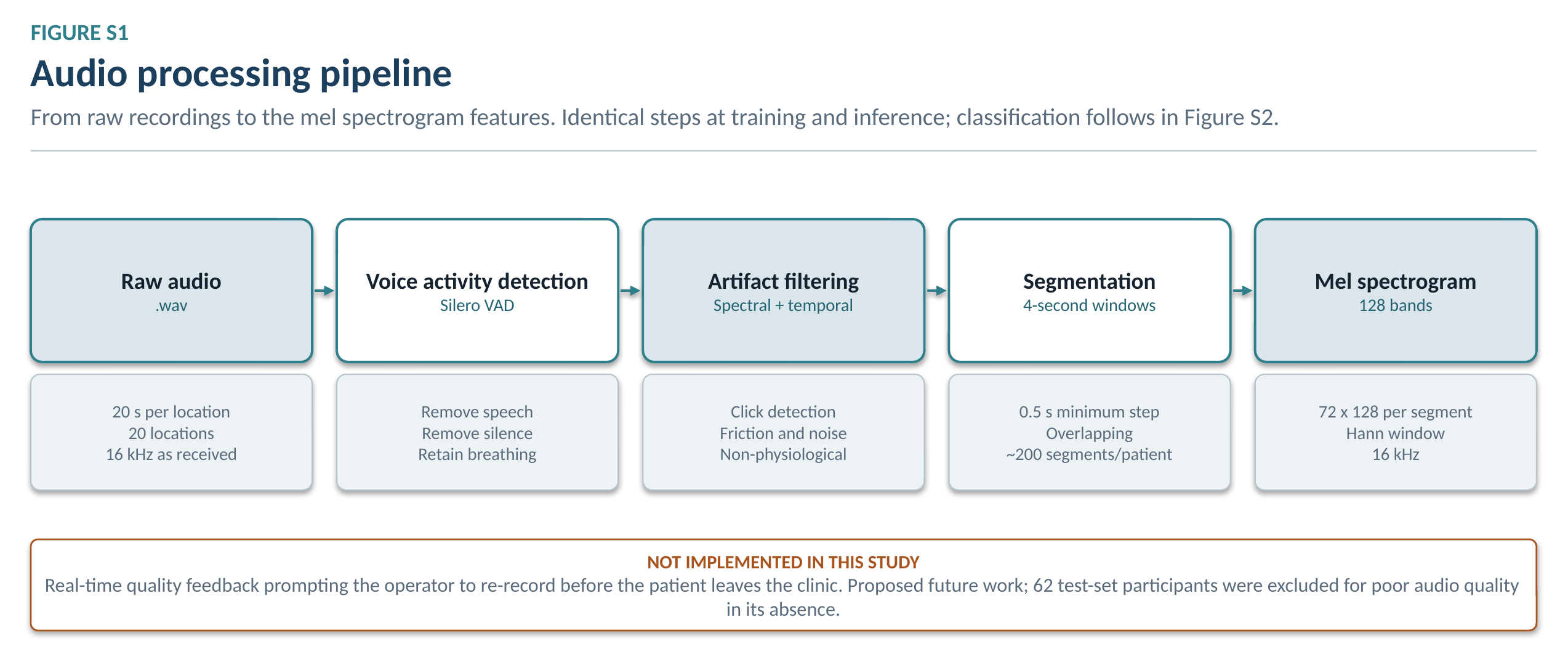

**Figure S2.** Deep Learning Autoencoder Architecture.

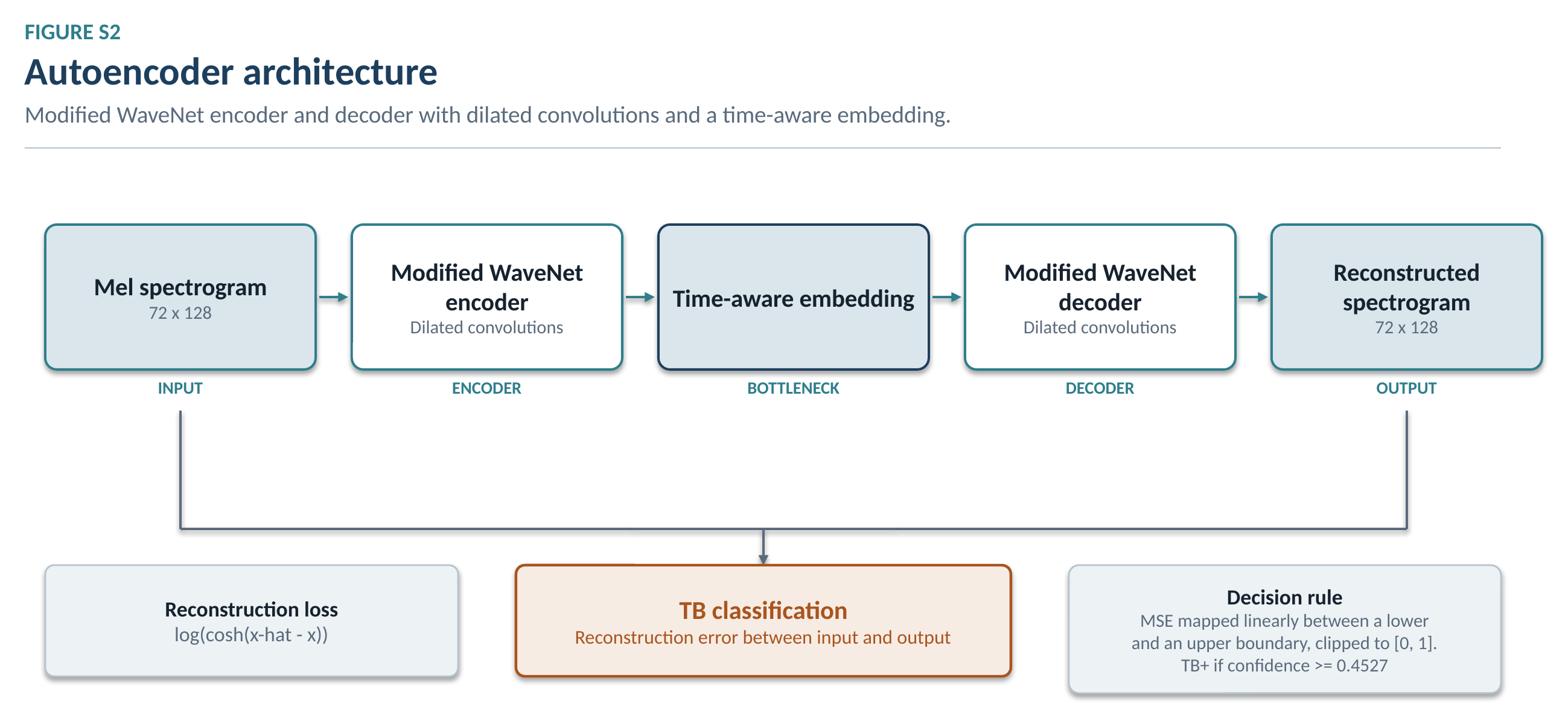

**Figure S3.** Two-stage Training Workflow. Unsupervised pretraining followed by contrastive learning fine-tuning with TB labels.

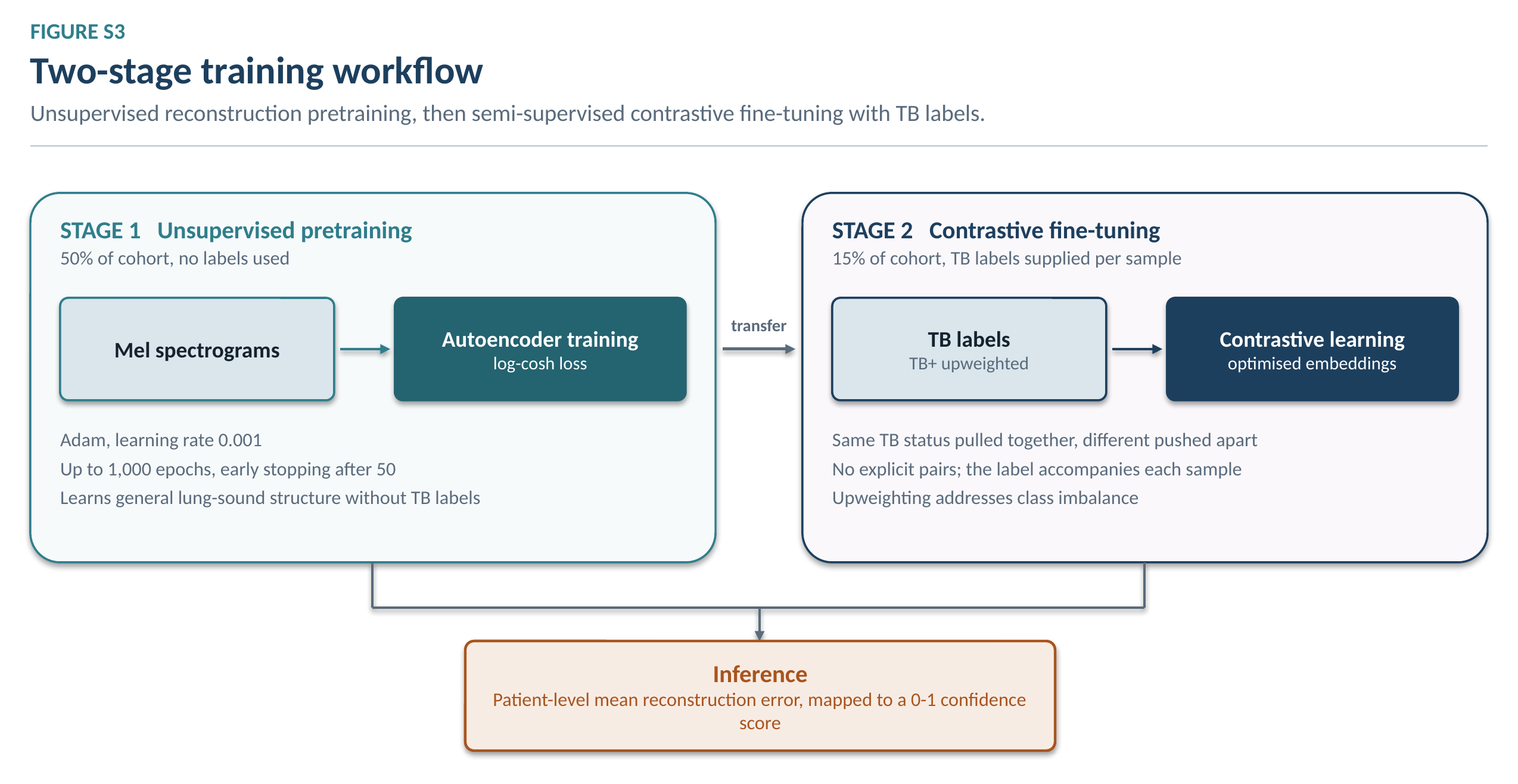

**Table S1.** Participant characteristics of training and test set allocations (N=1018).

|  | **Allocated to Training (N=695)** | **Allocated to Test Set (N=323)** | **P-value** |
| --- | --- | --- | --- |
| Age, median (IQR) | 41 (29 - 54) | 41 (30 - 54) | 0.67 |
| Female sex | 327 (47.05%) | 140 (43.34%) | 0.30 |
| PLHIV*** | 126 (18.12%) | 63 (19.50%) | 0.63 |
| BMI <18.5 | 137 (19.71%) | 69 (21.36%) | 0.60 |
| Prior TB* | 148 (21.29%) | 73 (22.60%) | 0.36 |
| *Sputum Xpert Ultra* |  |  | 0.08 |
| Negative | 544 (78.27%) | 251 (77.70%) |  |
| Positive | 149 (21.43%) | 67 (20.74%) |  |
| Indeterminate | 2 (0.28%) | 5 (1.54%) |  |
| *TB status (MRS)* |  |  | 0.86 |
| Negative | 520 (74.82%) | 242 (74.92%) |  |
| Positive | 167 (24.02%) | 76 (23.52%) |  |
| Indeterminate | 8 (1.15%) | 5 (1.54%) |  |

**Notes:** MRS, microbiological reference standard; PLHIV, people living with HIV. P-value from t-test for age (years), and chi-squared for all other comparisons. *missing HIV status for n=2 participants in the test set. **missing for n=3 participants in the training set.

**Table S2.** Participant characteristics of training set (N=695).

|  | **Included (N=543)** | **Excluded (N=152)** |
| --- | --- | --- |
| Age, median [IQR] | 42 [29-56] | 35 [27-47] |
| Female, n (%) | 257 (47.3%) | 70 (46.1%) |
| HIV-positive, n (%) | 90 (16.6%) | 36 (23.7%) |
| Prior TB, n (%) | 122 (22.5%) | 26 (17.1%) |
| BMI <18.5, n (%) | 101 (18.6%) | 35 (23.0%) |
| Xpert Ultra positive, n (%) | 117 (21.5%) | 32 (21.1%) |
| TB positive (MRS), n/N determinate** (%) | 129/543 (23.8%) | 38/144 (26.4%) |
| Country, n (%) |  |  |
| Philippines | 159 (29.3%) | 56 (36.8%) |
| South Africa | 125 (23.0%) | 25 (16.4%) |
| Uganda | 98 (18.0%) | 65 (42.8%) |
| Vietnam | 161 (29.7%) | 6 (3.9%) |

**Notes:** *Prior TB "not sure": 3 included, 1 excluded. **Xpert Ultra indeterminate: 2 included.

**Table S3.** R2D2 TB Network Authorship Group

| **Name** | **Affiliation** |
| --- | --- |
| Danaida Marcelo | De la Salle Medical and Health Sciences Institute, Cavite, Philippines |
| Laarean Perlas | De La Salle Medical and Health Science Institute, Cavite, Philippines |
| Gabriella Castillon | De La Salle Medical and Health Science Institute, Cavite, Philippines |
| Cherrie Ann Villarin | De La Salle Medical and Health Science Institute, Cavite, Philippines |
| Glen Ricasio | De La Salle Medical and Health Science Institute, Cavite, Philippines |
| Maria Marissa Golla | De La Salle Medical and Health Science Institute, Cavite, Philippines |
| Manuel Bodo | De La Salle Medical and Health Science Institute, Cavite, Philippines |
| Eleonor Garcia | De La Salle Medical and Health Science Institute, Cavite, Philippines |
| Camille Felizardo | De La Salle Medical and Health Science Institute, Cavite, Philippines |
| Leonedy Masangcay | De La Salle Medical and Health Science Institute, Cavite, Philippines |
| Mary Faith Angcaya | De La Salle Medical and Health Science Institute, Cavite, Philippines |
| Angelita Pabruada | De La Salle Medical and Health Science Institute, Cavite, Philippines |
| Zaida Palmer | DSI-NRF Centre of Excellence for Biomedical Tuberculosis Research, South African Medical Research Council Centre for Tuberculosis Research, Division of Molecular Biology and Human Genetics, Faculty of Medicine and Health Sciences, Stellenbosch University, Cape Town, South Africa |
| Desiree Lem Mbu | DSI-NRF Centre of Excellence for Biomedical Tuberculosis Research, South African Medical Research Council Centre for Tuberculosis Research, Division of Molecular Biology and Human Genetics, Faculty of Medicine and Health Sciences, Stellenbosch University, Cape Town, South Africa |
| Anathi Ngxakeni | DSI-NRF Centre of Excellence for Biomedical Tuberculosis Research, South African Medical Research Council Centre for Tuberculosis Research, Division of Molecular Biology and Human Genetics, Faculty of Medicine and Health Sciences, Stellenbosch University, Cape Town, South Africa |
| Charmaine Van der Walt | DSI-NRF Centre of Excellence for Biomedical Tuberculosis Research, South African Medical Research Council Centre for Tuberculosis Research, Division of Molecular Biology and Human Genetics, Faculty of Medicine and Health Sciences, Stellenbosch University, Cape Town, South Africa |
| Jane Fortuin | DSI-NRF Centre of Excellence for Biomedical Tuberculosis Research, South African Medical Research Council Centre for Tuberculosis Research, Division of Molecular Biology and Human Genetics, Faculty of Medicine and Health Sciences, Stellenbosch University, Cape Town, South Africa |
| Nonelwa Msengana | DSI-NRF Centre of Excellence for Biomedical Tuberculosis Research, South African Medical Research Council Centre for Tuberculosis Research, Division of Molecular Biology and Human Genetics, Faculty of Medicine and Health Sciences, Stellenbosch University, Cape Town, South Africa |
| Siphosethu Gonya | DSI-NRF Centre of Excellence for Biomedical Tuberculosis Research, South African Medical Research Council Centre for Tuberculosis Research, Division of Molecular Biology and Human Genetics, Faculty of Medicine and Health Sciences, Stellenbosch University, Cape Town, South Africa |
| Zintle Ntetha | DSI-NRF Centre of Excellence for Biomedical Tuberculosis Research, South African Medical Research Council Centre for Tuberculosis Research, Division of Molecular Biology and Human Genetics, Faculty of Medicine and Health Sciences, Stellenbosch University, Cape Town, South Africa |
| Chumani Hatile | DSI-NRF Centre of Excellence for Biomedical Tuberculosis Research, South African Medical Research Council Centre for Tuberculosis Research, Division of Molecular Biology and Human Genetics, Faculty of Medicine and Health Sciences, Stellenbosch University, Cape Town, South Africa |
| Nosimphiwe Booi | DSI-NRF Centre of Excellence for Biomedical Tuberculosis Research, South African Medical Research Council Centre for Tuberculosis Research, Division of Molecular Biology and Human Genetics, Faculty of Medicine and Health Sciences, Stellenbosch University, Cape Town, South Africa |
| Camray Botha | DSI-NRF Centre of Excellence for Biomedical Tuberculosis Research, South African Medical Research Council Centre for Tuberculosis Research, Division of Molecular Biology and Human Genetics, Faculty of Medicine and Health Sciences, Stellenbosch University, Cape Town, South Africa |
| Lusanda Yekani | DSI-NRF Centre of Excellence for Biomedical Tuberculosis Research, South African Medical Research Council Centre for Tuberculosis Research, Division of Molecular Biology and Human Genetics, Faculty of Medicine and Health Sciences, Stellenbosch University, Cape Town, South Africa |
| Lucy Asege | Walimu, Kampala, Uganda |
| Alice Bukirwa | Walimu, Kampala, Uganda |
| David Katumba | Walimu, Kampala, Uganda |
| Esther  Kisakye | Walimu, Kampala, Uganda |
| Wilson  Mangeni | Walimu, Kampala, Uganda |
| Job Mukwatamundu | Walimu, Kampala, Uganda |
| Annet Nakaweesa | Walimu, Kampala, Uganda |
| Martha  Nakaye | Walimu, Kampala, Uganda |
| Talemwa Nalugwa | Walimu, Kampala, Uganda |
| Irene Nassuna | Walimu, Kampala, Uganda |
| Irene Nekesa | Walimu, Kampala, Uganda |
| John Baptist Ssonko | Walimu, Kampala, Uganda |
| Hai Dang | Vietnam National Tuberculosis Program-University of California San Francisco Research Collaboration Unit; Center for Promotion of Advancement of Society, Hanoi, Vietnam |
| Thang Dinh | Hanoi Lung Hospital, Hanoi, Vietnam |
| Hang Do | Hanoi Lung Hospital, Hanoi, Vietnam |
| Huy Ha | Vietnam National Tuberculosis Program-University of California San Francisco Research Collaboration Unit, Center for Promotion of Advancement of Society, Hanoi, Vietnam |
| Nguyet Le | National TB reference Lab/ Vietnam National Lung Hospital, Hanoi, Vietnam |
| Xuyen Le | National TB reference Lab/ Vietnam National Lung Hospital, Hanoi, Vietnam |
| Anh Nguyen | Hanoi Lung Hospital, Hanoi, Vietnam |
| Hang Nguyen | Hanoi Lung Hospital, Hanoi, Vietnam |
| Hanh Nguyen | Vietnam National Tuberculosis Program-University of California San Francisco Research Collaboration Unit; Center for Promotion of Advancement of Society, Hanoi, Vietnam |
| Hoa Nguyen | Vietnam National Lung Hospital |
| Trang Trinh | Vietnam National Tuberculosis Program-University of California San Francisco Research Collaboration Unit; Center for Promotion of Advancement of Society, Hanoi, Vietnam |
| Maria del Mar Castro | Department of Infectious Disease and Tropical Medicine, Heidelberg University Hospital, Heidelberg, Germany |
| Ankur Gupta-Wright | Department of Infectious Disease and Tropical Medicine, Heidelberg University Hospital, Heidelberg, Germany |
| Margaretha de Vos | Department of Infectious Disease and Tropical Medicine, Heidelberg University Hospital, Heidelberg, Germany |
| Robert Castro | Center for Tuberculosis, University of California San Francisco, San Francisco, USA |
| Catherine Cook | Center for Tuberculosis, University of California San Francisco, San Francisco, USA |
| Rebecca Crowder | Center for Tuberculosis, University of California San Francisco, San Francisco, USA |
| Midori Kato-Maeda | Center for Tuberculosis, University of California San Francisco, San Francisco, USA |
| Tessa Mochizuki | Center for Tuberculosis, University of California San Francisco, San Francisco, USA |
| Patrick Phillips | Center for Tuberculosis, University of California San Francisco, San Francisco, USA |
| Hayley Poore | Division of Pulmonary & Critical Care Medicine, University of California Irvine, Orange, USA  Center for Tuberculosis, University of California San Francisco, San Francisco, USA |
| Kinari Shah | Center for Tuberculosis, University of California San Francisco, San Francisco, USA |
| Swati Sudarsan | Center for Tuberculosis, University of California San Francisco, San Francisco, USA |
| Tara Taeed | Division of Pulmonary and Critical Care Medicine, University of California San Francisco, San Francisco |
| Qiao Wang | Division of Pulmonary & Critical Care Medicine, University of California Irvine, Orange, USA  Center for Tuberculosis, University of California San Francisco, San Francisco, USA |
